# Predicting age using functional brain connectivity: a large-scale benchmark and validation

**DOI:** 10.64898/2026.12.18.26370939

**Authors:** Yiyan Pan, Ameya Kharade, Carmen Andreescu, Helmet T. Karim

## Abstract

Structural brain scans can provide insight into how old an individual’s brain appears. This observation has recently been formalized through machine learning models trained on healthy individuals to predict chronological age from structural magnetic resonance imaging (MRI), with deviations from predicted age shown to be elevated in several disorders, including depression, anxiety and dementia. More recently, functional brain connectivity has emerged as an additional modality of estimating brain age, capturing age-related patterns in brain function rather than structure. However, this has proved more challenging using brain connectivity compared to brain structure with reported accuracy varying widely across studies because functional-connectivity features are highly sensitive to site, scanner, sequence, and paradigm differences (rest vs task), and because benchmarking protocols are often inconsistent (different splits, baselines, and leakage-prone evaluation). As large multi-study datasets become the norm, there is a need for a simple, reproducible benchmark that quantifies (i) in-distribution performance under a clean train/validation/test protocol, (ii) the impact of rest vs task acquisitions, and (iii) the drop in performance under true external generalization. We conducted a large-scale benchmark on classical machine-learning approaches for functional brain-age prediction using functional connectivity features derived from a consistent preprocessing pipeline and harmonized using a Consistent Reference External Batch (CREB) bundle learned on training data and applied to all evaluation sets. We trained these models on 11,179 scans from 9 studies and tested them on 6,135 independent scans from 2 studies. We compared several traditional machine learning models and evaluated each model across train/validation/test splits as well as independent external cohorts. Using the principal components regression (PCR) model, we achieved mean absolute error (MAE) of 5.79 years in Train-Task, 6.91-7.74 years in test, and 8.62-10.21 years in independent test sets. In secondary cognitive validation in the Cambridge Centre for Ageing and Neuroscience (Cam-CAN) cohort, higher Addenbrooke’s Cognitive Examination Revised (ACE-R) and Cattell scores were associated with lower predicted brain age after adjustment for age, age^2^, and sex. This serves as a benchmark providing a practical reference point for future functional brain-age models and a direct estimate of the generalization gap.

## Introduction

Structural brain scans capture age-related changes in brain anatomy that reflect how old an individual’s brain appears. This concept has been extensively studied using machine-learning models trained to predict chronological age from structural magnetic resonance imaging (MRI) features, including gray-matter volume, cortical thickness, and white-matter integrity [1], [2]. Deviations between predicted brain age and chronological age, often termed the brain-age gap, have been shown to be higher in multiple clinical conditions, including Alzheimer’s disease and other dementias, major depressive disorder, anxiety disorders, and cognitive decline in aging populations [1], [3], [4]. As a result, structural brain age has emerged as a useful and interpretable biomarker of brain health. However, the vast majority of this literature has focused on brain structure rather than brain function. Studies attempting to estimate brain age from functional MRI (fMRI) or functional connectivity (FC) have generally reported worse and more variable prediction performance compared to structural approaches, highlighting unresolved challenges in functional brain-age modeling.

Aging is also associated with systematic changes in functional brain organization and large-scale brain connectivity, including reduced network segregation, altered hub structure, and shifts in within- and between-network connectivity [5]. These functional changes may capture aspects of brain aging that are distinct from structural degeneration. For example, in Alzheimer’s disease, functional and metabolic changes are detectable years before atrophy [6], [7], so functional measures may be sensitive to early changes that structural measures miss. Several studies have attempted to leverage functional connectivity to predict brain age using a range of machine-learning approaches, including linear models, kernel methods, and neural networks [8], [9], [10]. While these studies demonstrate the feasibility of functional-connectivity–based brain-age prediction, reported accuracy varies widely across datasets and methods [11], [12], [13]. Consequently, despite growing interest in functional brain-age models, the literature lacks a clear and consistent reference point for achievable performance and generalizability.

Reported prediction accuracy for functional-connectivity–based brain-age models vary widely across studies, limiting both interpretability and cross-study comparability. A major contributor to this variability is the high sensitivity of functional connectivity features to scanner manufacturer, site-specific effects, acquisition sequences, and experimental paradigms, including differences between resting-state and task-based fMRI [14]. Even subtle variations in preprocessing choices, such as motion correction strategies, nuisance regression, temporal filtering, parcellation schemes, and connectivity estimation, can substantially alter connectivity features and downstream prediction performance [15]. Inconsistent evaluation strategies, including non-standardized data splits, improper reuse of data during model selection, and lack of strict baselines, further exacerbate discrepancies across studies. Moreover, many functional brain-age studies rely solely on cross-validation within a single dataset or closely related cohorts and do not evaluate performance on truly independent external datasets, a practice known to inflate apparent accuracy [16]. As a result, despite increasing methodological sophistication, the true generalizability of functional brain-age models remains poorly characterized.

With the increasing availability of large, publicly accessible neuroimaging datasets spanning a wide age range and multiple acquisition protocols, there is a growing need for standardized and transparent benchmarking frameworks. Robust benchmarking should explicitly distinguish between in-distribution performance, evaluated on held-out data drawn from the same studies as the training set, and performance on truly independent external datasets that reflect realistic domain shifts. However, many existing studies employ evaluation protocols that risk information leakage during preprocessing, harmonization, or model selection, or that omit meaningful baseline models against which performance gains can be interpreted [17]. In addition, functional-connectivity–based brain-age modeling requires harmonization strategies that can be learned on training data and applied consistently to unseen datasets without joint access to evaluation sets [18], [19]. A simple, reproducible benchmark that incorporates these principles would provide a clearer and more interpretable reference point for assessing methodological advances in functional brain-age prediction.

In this manuscript, we present a large-scale benchmark of classical machine-learning models for functional brain-age prediction across multiple publicly available datasets. Functional connectivity features are derived using a consistent preprocessing and feature-extraction pipeline applied uniformly across all studies. To address site- and acquisition-related variability while preventing information leakage, we apply a harmonization strategy based on a Consistent Reference External Batch (CREB) [18] learned exclusively from the training data and then applied to all validation, test, and external cohorts without leakage. Models are evaluated using clean train, validation, and test splits, as well as multiple fully independent external datasets to explicitly quantify generalization. Together, this benchmark provides a practical reference for expected performance and a direct estimate of the remaining generalization gap in functional-connectivity–based brain-age modeling.

## Methods

### Data Overview

We downloaded publicly available datasets with T1-weighted MRI and fMRI – including only data from healthy controls. Data were converted to Brain Imaging Data Structure (BIDS) and split into 9 training studies (n=2,269; ages 18–97) and 2 external test studies (n=886; ages 18–89). We benchmarked functional brain-age prediction from fMRI across multiple public studies with rest and task acquisitions. Data were organized into Train (Rest, Task), Validation (Rest, Task), Test (Rest, Task), and independent external cohorts (Aging: Rest; Cam-CAN: Rest and Movie). Information on each study and magnetic resonance (MR) sequence information is presented in supplemental table 1 - the train and test data are split. For each dataset, we additionally have a document that describes in greater detail each dataset, their inclusion/exclusion criteria, and MR acquisition - these are in supplemental documents 1-11. Brief descriptions are below; full descriptions repeated verbatim from previous work [18] in supplemental documents 1-11.

### Training/Testing Data

All datasets comprised of healthy controls only. Nine studies formed the training set and two served as fully independent held-out test sets. For every dataset, full inclusion/exclusion criteria and MR acquisition are detailed in supplemental documents 1-11, with per study MR sequences in supplemental table 1.

### Training studies

#### Human Connectome Project (HCP) Young Adult (HCP-YA)

This study mapped the healthy human connectome in young adults aged 22-37 (1200 Subject release). Each participant had one visit, and we used resting-state fMRI. All scans were collected on a 3T Siemens Skyra Connectom scanner at Washington University in St. Louis (supplemental document 1).

#### Blood-oxygen-level-dependent (BOLD) variability during cognitive control for an adult lifespan sample (BVDCC)

This study examined age-related changes in large-scale brain networks during cognitive control in 158 participants, each with a single session. We used resting-state fMRI and three tasks (n-back working memory, Go/No-go, and transportation switch). Data were collected on a 3T Siemens Trio scanner (supplemental document 2).

#### Dallas Lifespan Brain Study (DLBS)

This study was designed to integrate brain and cognition across the adult lifespan in 464 participants, scanned at up to 3 timepoints 4-5 years apart. We used resting-state fMRI and three tasks (ventral visual, words, and scene), including all runs. The first two timepoints were collected on a 3T Philips Achieva scanner at the University of Texas Southwestern Medical Center and the third on a newer 3T Achieva scanner at the same site (supplemental document 3).

#### Southwest University Adult Lifespan Dataset (SALD)

This study examined the developmental trajectory of the brain and changes in network function with aging in 494 participants, each with a single session. We used resting-state fMRI. Data were collected on a 3T Siemens Trio scanner at the Southwest University Center for Brain Imaging (supplemental document 4).

#### Bilingualism and the brain (Bilingual)

This study examined neural effects of individual language differences in 64 healthy bilingual adults, each with a single session. We used resting-state fMRI only; the flanker task runs were not included. Data were collected on a 3T Siemens Prisma scanner (supplemental document 5).

#### University of California, Los Angeles (UCLA) Consortium for Neuropsychiatric Phenomics LA5c Study (UCLA-CNP)

This study focused on memory and cognitive control in healthy individuals and individuals with neuropsychiatric disorders; we used only data from healthy controls (130 enrolled). We used resting-state fMRI and seven tasks (balloon analog risk, breath-holding, paired associates memory encoding and retrieval, spatial working memory capacity, stop-signal, and task switching). Data were collected on a 3T Siemens Trio scanner (supplemental document 6).

#### Functional Connectivity of Music-Induced Analgesia in Fibromyalgia (Music)

This study examined the analgesic effect of music on chronic pain in 20 participants with fibromyalgia and 20 healthy controls; we used only the controls. Each participant had 4 resting-state runs (before and after music, and before and after pink noise). Data were collected on a 3T GE Discovery 750W scanner (supplemental document 7).

#### Brain connectivity predicts placebo response across chronic pain clinical trials (Placebo)

This cross-sectional study tested whether clinical placebo response can be predicted from resting-state connectivity in 76 participants, of whom 20 were healthy controls; we used only the controls. We used resting-state fMRI. Data were collected on a 3T Siemens Trio scanner at the Northwestern University Feinberg School of Medicine (supplemental document 8).

#### Resting state with closed eyes for patients with depression and healthy participants (Depression)

This cross-sectional study examined resting-state network differences between depressed and healthy participants in 72 participants, of whom 21 were healthy controls; we used only the controls. We used eyes-closed resting-state fMRI. Data were collected on a 3T Philips Ingenia scanner at the International Tomography Center, Novosibirsk (supplemental document 9).

### Testing studies

#### Cambridge Centre for Ageing and Neuroscience (Cam-CAN)

Cam-CAN is a cross-sectional adult lifespan study of age-related changes in cognition and in brain structure and function. There were 653 participants; we used resting-state and movie-watching fMRI. All scans were collected on a 3T Siemens TIM Trio with a 32-channel head coil at the Medical Research Council Cognition and Brain Sciences Unit in Cambridge, UK (supplemental document 10).

#### Neurocognitive aging data release with behavioral, structural, and multi-echo functional MRI measures (Aging)

This dataset was designed to study neurocognitive aging in 301 participants from 2 sites. Each participant had two resting-state scans, one of them multi-echo. Site 1 used a 3T GE Discovery MR750 with a 32-channel head coil at the Cornell Magnetic Resonance Imaging Facility, and site 2 a 3T Siemens Tim Trio with a 32-channel head coil at the York University Neuroimaging Center in Toronto (supplemental document 11).

### Preprocessing and features

Briefly, MRI preprocessing was conducted using Singularity images of fMRIPrep v23.2.3 and XCP-D v0.10.5; outputs were in MNI152NLin2009cAsym [20], [21], [22]. We provided full details of the preprocessing in supplemental document 12 and 13 for fMRI prep and XCP-D, respectively. FreeSurfer processing was disabled; fieldmap-less susceptibility distortion correction was used when fieldmaps were unavailable; and skull stripping was skipped when already provided. Functional preprocessing included motion correction (mcflirt), slice-timing correction only when metadata were present, distortion correction, and registration [23]. Framewise displacement (FD) was computed and frames with FD>0.5 mm were flagged as outliers [24]. Nuisance regression used anatomical component-based noise correction (aCompCor) white matter/cerebrospinal fluid components after high-pass filtering at 0.008 Hz (retaining components explaining 50% variance) plus expanded motion regressors (derivatives + quadratic terms) [25]. Parcelwise time series were extracted with the 4S456 atlas (456 parcels) [26], [27]. For each run we computed the 456×456 Pearson-correlation functional-connectivity (FC) matrix and vectorized the upper triangle as features. FC feature matrices were stored as wide Parquet tables; predictors were all non-metadata columns (excluding at minimum filename, age, SITE, and Sex_F). Rows with missing age or any missing values in predictors were removed. Runs were excluded if <3 min remained after censoring, >20% of volumes were censored, or any 1-min window had >50% censored volumes; dataset-provided quality control flags (e.g., ghosting) were also applied. FC was augmented by generating 4 additional connectivity matrices per run from random contiguous chunks (≥3 min). Missing FC entries were imputed by sampling from 3,000 synthetic matrices generated from the training-set FC mean/variance. Aspects of data augmentation and data imputation are further detailed in supplemental document 14 and 15, respectively.

### Harmonization

All FC features were harmonized using our novel two-step harmonization approach called consistent reference external batch or CREB harmonization [18]. This approach conducts estimation of a prior using a ‘bundle’ learned on Train-Rest and Train-Task and then was applied to all other sets. This allows for harmonization in a two-step procedure that prevents data leakage from train to test sets. CREB was fit with biological covariates (age, sex) to preserve age-related variance while estimating additive and multiplicative site effects from training data only; the learned bundle was then used to harmonize each evaluation set without joint access to other splits. We have previously shown that CREB can harmonize similar to ComBat [18].

### Training protocol

To reduce selection leakage, we used two models per algorithm. Model 1 trained on Train-Rest and was evaluated on Val-Rest. Model 2 retrained on Train-Rest+Val-Rest and was evaluated on Test-Rest, Test-Task, Train/Val-Task, and both independent cohorts.

### Models

We trained and evaluated 4 models and compared them to a baseline model. The zero-rule (ZeroR) baseline model computes the mean age of each evaluation set as a prediction ignoring all features – this is a reference model for comparison for each set. This is an important reference given that some samples have a small age range (e.g., HCP-YA with 22-37 years old), which may result in better performance by chance.

Model 1: Our first model used principal component regression (PCR) by first conducting principal components analysis (PCA) on the feature set retaining all components and then conduct regression using ordinary least squares.

Model 2: Our second model used support vector regression (SVR) with hyperparameter optimization of the kernel (sigmoid, radial basis function), C, gamma, and epsilon using successive halving grid search with a nested 3-fold cross-validation optimizing R^2^ [28].

Model 3: Our third model used elastic net regression by optimizing alpha and L1 ratio via successive halving grid searching with a nested 5-fold cross-validation optimizing MAE [29].

Model 4: Our fourth model combined PCR with extreme gradient boosting (XGBoost) [30].

This involved first conducting PCR (similar to model 1) and estimating the residuals (difference between predicted age and actual age). We then fit XGBoost regressor trained to predict these residuals using the raw connectivity features with hyperparameter optimization of the number of estimators, max depth, learning rate, subsample proportion, feature subsample proportion, alpha, and lambda using successive halving grid search with 3-fold cross-validation optimizing R^2^.

### Evaluation and statistics

Primary performance was estimated with mean absolute error (MAE, years); Pearson r and R^2^ were also reported. For each dataset/model, improvement over the ZeroR baseline was assessed using a one-sample t-test on per-subject absolute errors with null hypothesis comparing MAE to MAE of the zeroR.

### Cognitive validation (Cam-CAN)

For the Cam-CAN cohort, cognitive and behavioral measures were obtained from the publicly available dataset documentation. Brain age (BA) was defined as the predicted age output from the trained model. To avoid repeated observations from the same participant, cognitive analyses used only the original, non-augmented resting-state FC matrix of each participant (one observation per participant), harmonized with the same CREB bundle and scored with the same trained model. Linear regression models were fit with BA as the dependent variable and each cognitive score as the primary independent variable, adjusting for chronological age, quadratic age, and sex.

Regression coefficients and associated statistics were estimated for each cognitive metric. Global cognitive performance was measured using the Addenbrooke’s Cognitive Examination Revised (ACE-R) [31], using the total score and the five domain scores, including attention/ orientation, memory, verbal fluency, language and visuospatial function. Fluid intelligence was measured using the standard form of the Cattell Culture Fair Test [32], using the total score and its four nonverbal subtest scores (series completion, classification, matrices, and conditions). All regression analyses were two-sided, with statistical significance assessed at α = 0.05. Model assumptions were evaluated using standard residual diagnostics. These analyses test whether functional brain-age estimates derived from harmonized functional connectivity capture cognitive and clinical variation beyond chronological age.

### Interpretability

To determine which networks drive predictions, we performed a network permutation test in which a constant number of nodes, matching the minimum network size of 10, was permuted within each network. In each of 1,000 iterations, all edges incident to those nodes were shuffled using a single shared row permutation. We then recorded the resulting increase in MAE relative to the unpermuted model. We ran this procedure for both the PCR and elastic-net models on five held-out datasets (test rest, test task, aging rest, Cam-CAN rest, Cam-CAN movie). Within each run we ran a one-sided permutation test measuring if the MAE increase exceeded 0. These were then Fisher-combined across the two models within each dataset and across the five datasets, and the resulting network level values were false discovery rate (FDR) corrected.

## Results

### Model Performance on Age Prediction

Across internal splits, PCR and ElasticNet were the most accurate and stable, while SVR and PCR combined with XGBoost did not improve performance. Results are shown in table 1 and figure 1.

**Table 1.**
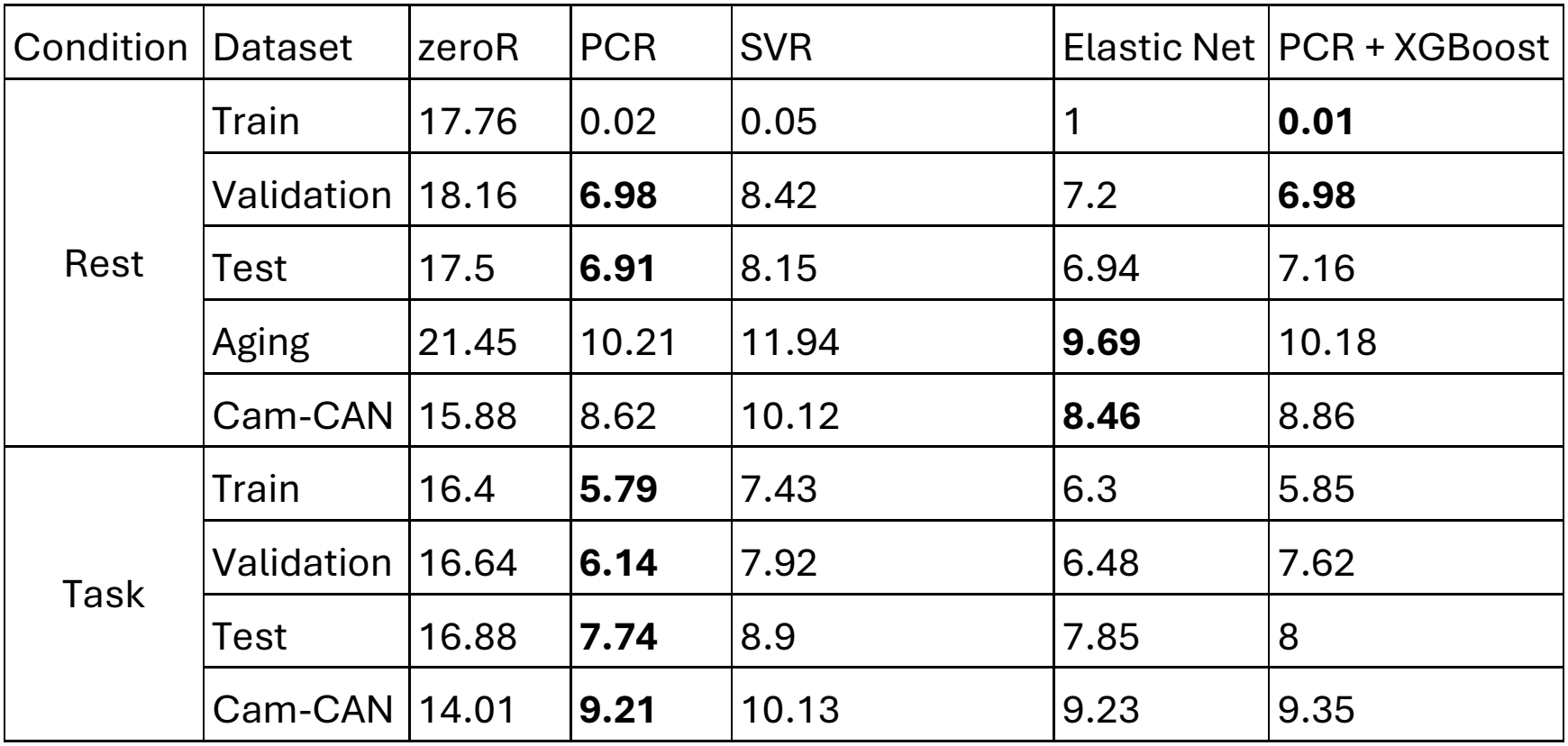
Model performance in mean absolute error (MAE) across all data splits/sets. zeroR represents “dummy MAE”, which is expected mean absolute error under the assumption that the model has no predictive ability of age. Best performance per row is bolded.

**Figure 1.**
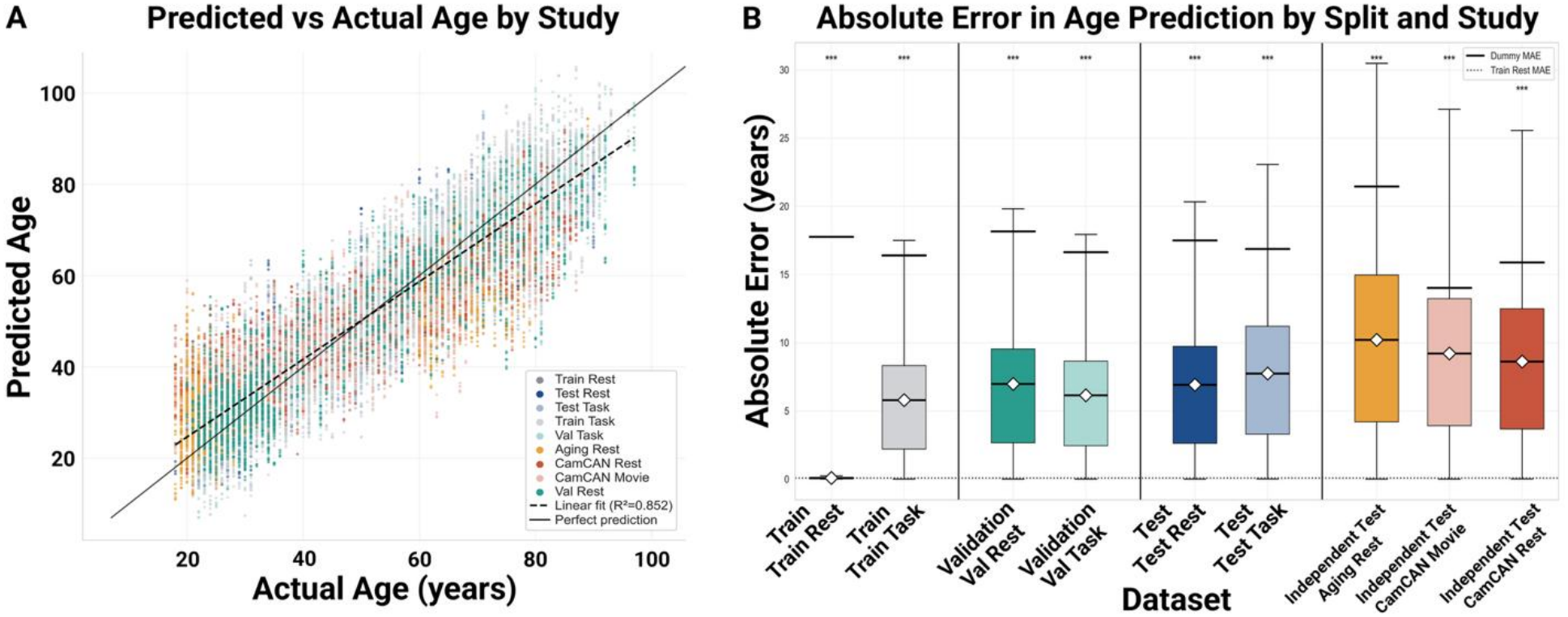
PCR performance across datasets. A) The scatter plot showing predicted age versus chronological age, with each dataset being separately colored. B) Boxplots showing performance on all datasets, with the model showing statistically significant improvements over zeroR prediction values for each (shown as a black line). All models showed significant improvements compared to the ZeroR model (shown by *).

In held-out data, PCR predicted age with an MAE of 6.98 years at rest (r = 0.90, R^2^ = 0.80) and 6.14 years during task (r = 0.92, R^2^ = 0.84) in the validation set, and 6.91 years at rest (r = 0.90, R^2^ = 0.81) and 7.74 years during task (r = 0.88, R^2^ = 0.77) in the test set. Training MAE for the task model was 5.79 years (r = 0.92, R^2^ = 0.85). Error was higher in the independent cohorts. At rest, MAE was 8.62 years in Cam-CAN (r = 0.84, R^2^ = 0.67) and 10.21 years in Aging (r = 0.86, R^2^ = 0.70). During movie viewing in Cam-CAN, MAE was 9.21 years (r = 0.74, R^2^ = 0.55).

In held-out data, Elastic Net predicted age with an MAE of 7.20 years at rest (r = 0.89, R^2^ = 0.80) and 6.48 years during task (r = 0.91, R^2^ = 0.82) in the validation set, and 6.94 years at rest (r = 0.90, R^2^ = 0.81) and 7.85 years during task (r = 0.87, R^2^ = 0.76) in the test set. Training MAE for the task model was 6.30 years (r = 0.91, R^2^ = 0.82). Error was higher in the independent cohorts. At rest, MAE was 8.46 years in Cam-CAN (r = 0.83, R^2^ = 0.68) and 9.69 years in Aging (r = 0.87, R^2^ = 0.73). During movie viewing in Cam-CAN, MAE was 9.23 years (r = 0.74, R^2^ = 0.54).

Both models showed a 2-4 year performance drop from Train-Task through validation to the independent cohorts, with Rest and Task differing by less than 1 year.

In the network permutation test, the 9-network importance ordering was Cerebellum, Salience/Ventral Attention, Somato-Motor, Default, Control, Visual, Subcortical, Dorsal Attention, and Limbic, with all nine significant in the cross-dataset analysis (Table 2). Across models and datasets, Salience/Ventral Attention and Somato-Motor were the most reproducible cortical signals, replicating in both models across all five datasets. Values for each model and dataset are in Supplemental Table 2.

**Table 2.** Cross-dataset summary of the network permutation test. Mean ΔMAE is the mean increase in mean absolute error (MAE, years) when 10 nodes of the network were permuted, averaged across both models (PCR and elastic net) and all five held-out datasets. Cross-dataset FDR q is the FDR-corrected value after Fisher-combining the one-sided permutation p values across the two models within each dataset and then across the five datasets. The last column is the number of datasets in which the network was significant (FDR-corrected q < 0.05) in both models.

| **Network** | **Mean ΔMAE** | **Cross-dataset FDR q** | **Datasets significant in both models** |
|---|---|---|---|
| **Cerebellum** | 0.368 | 2.7 × 10<sup>−18</sup> | 5/5 |
| **Salience/Ventral Attention** | 0.354 | 9.9 × 10<sup>−18</sup> | 5/5 |
| **Somato-Motor** | 0.327 | 9.9 × 10<sup>−18</sup> | 5/5 |
| **Default** | 0.265 | 1.3 × 10<sup>−15</sup> | 4/5 |
| **Control** | 0.190 | 2.6 × 10<sup>−12</sup> | 4/5 |
| **Visual** | 0.180 | 7.7 × 10<sup>−9</sup> | 3/5 |
| **Subcortical** | 0.178 | 1.3 × 10<sup>−15</sup> | 5/5 |
| **Dorsal Attention** | 0.139 | 2.9 × 10<sup>−6</sup> | 1/5 |
| **Limbic** | 0.071 | 6.5 × 10<sup>−6</sup> | 2/5 |

### Cognitive validation

Across the Cam-CAN resting-state cohort, higher global cognitive performance was associated with lower predicted brain age after adjustment for centered chronological age, centered quadratic age, and sex (Figure 2). Using predicted brain age derived from the PCR model, each 1-point higher ACE-R total score was associated with a 0.22-year lower predicted brain age (B=-0.221, standard error (SE)=0.076, beta=-0.083, t=-2.90, p=0.004, n=491). Each 1-point higher Cattell total score was associated with a 0.26-year lower predicted brain age (B=-0.263, SE=0.067, beta=-0.145, t=-3.94, p < 0.001, n=480). At the subdomain level, ACE-R visuospatial and fluency scores were each associated with lower predicted brain age, whereas ACE-R attention/orientation, language, and memory were not. All four Cattell subscores were negatively associated with predicted brain age. After Benjamini-Hochberg FDR (BH-FDR) correction across the nine subtests, ACE-R visuospatial and fluency scores and Cattell series completion, classification, and matrices remained significant, whereas Cattell conditions did not.

**Figure 2.**
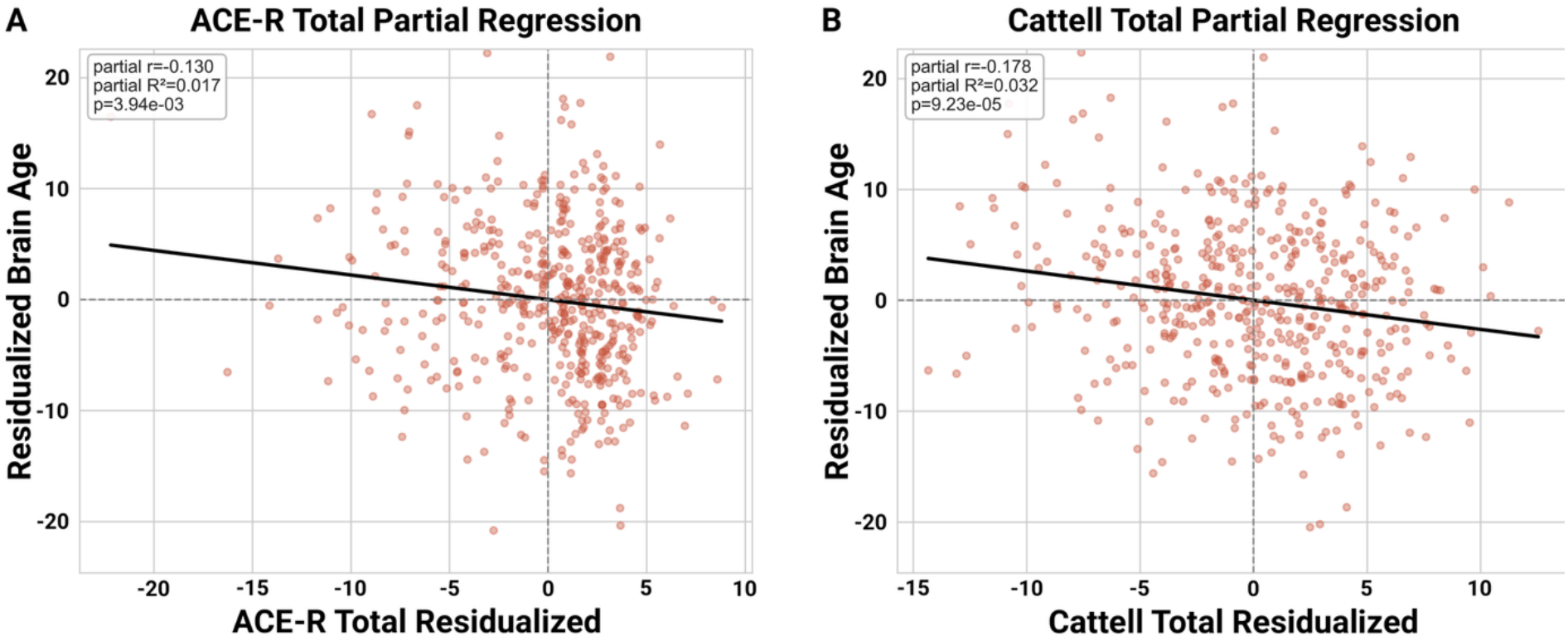
Partial regression plots showing the covariate-adjusted association between global cognitive performance and predicted brain age in the Cam-CAN resting-state cohort. In each panel, both the cognitive score and the predicted brain age were residualized with respect to chronological age, quadratic age, and sex; the black line shows the fitted partial association from the linear model BA ~ age_z + age2_z + sex_f + cognitive score. (A) ACE-R total (n=491). (B) Cattell total (n=480). Higher performance/scores on the ACE-R and Cattell tests were significantly associated with lower predicted brain age. Insets show partial r, partial R^2^, and two-sided p values.

## Discussion

Our work serves as a practical benchmark for fMRI brain-age prediction/modeling and quantifies the error inflation from generalization to truly independent datasets. PCR performed among the best of our models while also being the lightest to run and train. ElasticNet performed comparably, while SVR and PCR + XGBoost performed worse despite having greater complexity. Accuracy was consistent across resting-state and task-based acquisition, supporting the idea of functional brain age being a persistent marker across paradigms under the same processing pipeline. The performance decline on fully independent external datasets shows that in-distribution accuracy and large training data do not guarantee real-world generalization. Finally, brain-age was significantly associated with cognitive scores in the independent Cam-CAN dataset, providing construct validity.

The most relevant prior fMRI brain-age models are those that show performance on independent cohorts, rather than reporting the lowest in-sample error. Early work showed that support vector machine (SVM) multivariate pattern analysis could predict individual brain maturity from functional connectivity (FC), establishing an individual-level developmental signal [8]. Li et al. used convolutional neural networks on fine-grained resting-state FC, showing that denser voxel-wise representations improve brain-age prediction [9]. Other work focused on interpretability and generalization: using PCA-based linear latent-variable models and testing generalization from Cam-CAN to HCP and Advanced Telecommunications Research Institute International (ATR) Wide-Age-Range datasets [10], or training a resting-state fMRI (rsfMRI) model on the Philadelphia Neurodevelopmental Cohort and testing it on the independent Healthy Brain Network sample, where MAE rose from 2.43 years in cross-validation to 4.24 years in the independent sample (ages 8-22) [13]. One study showed that FC brain-age models trained on healthy controls showed directionally inconsistent effects in preclinical versus symptomatic Alzheimer’s cohorts, showing the difficulty of consistent interpretability and generalization [11]. More recent graph neural network (GNN) and multimodal structural-plus-functional models are often disease- or modality-specific and not directly comparable to wider external-validation benchmarks. Direct rest-versus-task comparisons are rarer. However, one study found that movie-watching and resting-state FC predicted brain age comparably in Cam-CAN, with elastic-net MAEs of 7.32 and 7.41 years under 10-fold cross-validation within that dataset [12]. By contrast, with Cam-CAN fully held out, our errors were 8.46-8.62 years for rest and 9.21-9.23 years for movie. Of these studies, only two applied a trained model to data from a separate study, and each trained on a single resting-state cohort: one tested on 80 HCP participants aged 22-37 and a second sample aged 20-70 [10], and the other only in youths aged 8-22 [13]. The rest relied on cross-validation, held-out splits, or repeating the analysis separately in each dataset [8], [9], [11], [12]. None tested a model trained on multiple studies in fully held-out cohorts spanning rest and task. These figures are not like-for-like: most prior estimates come from cross-validation or held-out splits within the training cohorts (for example, 8.20 years MAE in a held out split of an adult-lifespan sample [11]), whereas our external measures come from studies the models had never been exposed to.

Our benchmark addresses these gaps by including resting-state and task-based fMRI, multiple classical models, internal held-out splits, and fully independent external datasets, with model development explicitly separated from final evaluation. Its key strength is the breadth of evaluation: models trained on nine studies were tested on fully held-out cohorts across resting-state and task fMRI. PCR and ElasticNet were the most stable, with internal test MAEs of roughly 6.9-7.9 years and external MAEs of roughly 8.5-10.2 years.

This design is important because FC is highly sensitive to acquisition, so any reported performance varies widely, and real improvements are hard to tell apart from confounds such as a narrow age range, leaky preprocessing, or non-independent evaluation [16], [17]. Deep-learning and multimodal models may report a lower apparent error, but differences in modality, age range, cohort composition, and split strategy make them hard to compare. Our contribution is a rigorous, reproducible baseline for generalizable functional brain-age prediction. We recommend future work to report workflows that separate model tuning from their final evaluation, show domain shift explicitly with traveling-subject or robustness analyses, and create models designed for external generalization.

The associations with ACE-R and Cattell scores give the functional brain-age estimates construct validity. In the Cam-CAN resting-state group, higher ACE-R and Cattell total scores were significantly associated with lower predicted brain age after adjusting for chronological age, quadratic age, and sex, indicating that the marker captures cognitive status beyond chronological age. ACE-R is a broad screening measure spanning attention/orientation, memory, verbal fluency, language, and visuospatial function, whereas the Cattell Culture Fair Test measures fluid intelligence. Significant negative associations for both indicate that individuals with younger-presenting brains perform better across general cognitive testing and fluid reasoning. This agrees with the state of the broader brain-age literature, in which higher predicted brain-age tracks poorer cognitive scores [33], and with FC-aging work connecting age-related changes in functional network organization [5], [34], like reduced modularity, to cognitive decline [35]. The marker therefore captures cognitively meaningful variation that chronological age does not explain, which makes it useful beyond a purely statistical age predictor.

Our work has several limitations. First, although our sample was large and included fully independent datasets, we only tested on healthy controls, so our benchmark does not establish clinical application in patient or disease-specific settings. Second, FC is sensitive to acquisition, motion, preprocessing, parcellation, and scan duration; despite a consistent pipeline and CREB harmonization, residual non-biological effects likely remain. Third, the benchmark covers classical machine learning models rather than deep-learning or foundation-model architectures, so it is a practical baseline benchmark rather than an upper bound on possible performance. Fourth, task paradigms differed across datasets, so task-based performance should be kept in mind with heterogeneous acquisitions rather than a single standardized paradigm. Task connectivity may also reflect the particular cognitive domain a task engages more than global aging, although task and rest performance differed by less than a single year in our healthy sample evaluation. Finally, the Cam-CAN cognitive validation was cross-sectional, so the ACE-R and Cattell associations support construct validity but cannot determine whether predicted brain age forecasts future cognitive decline.

In conclusion, our work provides a practical, large-scale, benchmark for predicting brain age from functional connectivity across resting-state and task-based fMRI. PCR and ElasticNet were strongest and most stable, while more complex nonlinear models did not substantially lower the error of prediction. The models’ performance declined on fully independent external cohorts, showing that external generalization remains a central challenge. Associations between lower predicted brain age and better ACE-R and Cattell scores indicate that this marker captures cognitive-aging variation beyond just chronological age. This benchmark offers a practical reference point for future studies, and progress in such future work should be judged less by models’ in-distribution accuracy and more by leakage-awareness, external generalization, and biological interpretability.

## Supporting information

Supplemental_Document_15_Data_Imputation

HCP YA description

BVDCC description

DLBS description

SALD description

Bilingual description

UCLA-CNP description

Music description

Placebo description

Depression description

camcan description

Aging description

fmri prep description

xcpd description

data augmentation

## Data Availability

All data are available publicly and access to each dataset and their location is noted in the manuscript.

## Acknowledgements/Funding

HTK was funded by K01MH122741.

## Data Availability

All data is publicly available online - supplemental documents indicate how to gain access to each study presented.

## Ethics

We used publicly available data that had been previously collected. All studies were reviewed and approved by local Institutional Review Boards or Ethics Committees. In addition, all participants gave written informed consent.

## Author Contribution

Conceptualization – YP, AK, CA, HTK; Data Curation – YP, AK, HTK; Formal Analysis – YP, AK, HTK; Writing original draft – YP, AK, HTK; Writing reviewing and editing – YP, AK, CA, HTK.

