## supplemental table 1 for "Predicting age using functional brain connectivity: a large-scale benchmark and validation"

**Supplemental Table 1.** Participant’s demographic and MRI parameters of each dataset used in the analysis.

| **Train Dataset** | **Age (yrs)** | **%Female** | **TR (ms)** | **TE (ms)** | **Fieldmap** | **# Rest/**  **# Non-Rest** |
| --- | --- | --- | --- | --- | --- | --- |
| HCP-YA | 22-37 | 54.4% | 720 | 33.1 | Yes | 1083, 0 |
| BVDCC | 20-86 | 62.7% | 2000 | 27.0 | No | 157, 470 |
| DLBS | 21-97 | 61.9% | 2000 | 30.0 | No | 1442, 5025 |
| SALD | 19-80 | 62.2% | 2000 | 30.0 | No | 792, 0 |
| Bilingual | 18-52 | 76.6% | 1500 | 30.0 | Yes | 64, 0 |
| UCLA-CNP | 21-50 | 43.0% | 2000 | 30.0 | No | 1298, 0 |
| Music | 21-70 | 100.0% | 3000 | 40.0 | No | 156, 0 |
| Placebo | 44-78 | 52.6% | 2500 | 30.0 | No | 76, 0 |
| Depression | 19-55 | 73.6% | 2500 | 35.0 | No | 62, 0 |
| **Testing Dataset** | **Age (yrs)** | **%Female** | **TR (ms)** | **TE (ms)** | **Fieldmap** | **# Rest/**  **# Non-Rest** |
| CamCAN Rest+Movie | 18-88 | 50.5% | 1960 or 2470 | 30.0 | No | 605, 527 |
| Aging | 18-83 | 56.1% | 3000 | 13.7, 30.0, 47.0 | No | 592, 0 |

TR: Repetition Time; TE: Echo Time. The TR column for the CamCAN dataset contains both values for resting task and movie task. The Rest, Non-Rest column contain runs that we used as input for our pre-processing. Since Aging is multi-echo dataset, the TE columns contains all 3 echo times.

Adapted from Table 1 of: Kharade A, Pan Y, Andreescu C, Karim HT. CREB: Consistent Reference External Batch Harmonization. *bioRxiv*. Published online March 12, 2026. doi:10.64898/2026.03.10.710874
