## supplemental table 2 for "Predicting age using functional brain connectivity: a large-scale benchmark and validation"

| **Network** | **PCR** | | | | | **Elastic Net** | | | | | **Cross-dataset** | | |
| --- | --- | --- | --- | --- | --- | --- | --- | --- | --- | --- | --- | --- | --- |
|  | **Test Rest** | **Test Task** | **Aging Rest** | **Cam-CAN Rest** | **Cam-CAN Movie** | **Test Rest** | **Test Task** | **Aging Rest** | **Cam-CAN Rest** | **Cam-CAN Movie** | **Mean ΔMAE** | **FDR q** | **Both models** |
| **Cerebellum** | 0.289* | 0.380* | 0.683* | 0.369* | 0.154* | 0.262* | 0.291* | 0.694* | 0.423* | 0.137* | 0.368 | 2.7 × 10^−18^ | 5/5 |
| **Salience/Ventral Attention** | 0.279* | 0.399* | 0.541* | 0.322* | 0.214* | 0.262* | 0.425* | 0.600* | 0.281* | 0.218* | 0.354 | 9.9 × 10^−18^ | 5/5 |
| **Somato-Motor** | 0.226* | 0.280* | 0.527* | 0.354* | 0.260* | 0.221* | 0.306* | 0.514* | 0.350* | 0.234* | 0.327 | 9.9 × 10^−18^ | 5/5 |
| **Default** | 0.249* | 0.304* | 0.434* | 0.266* | 0.134* | 0.216* | 0.284* | 0.409* | 0.256* | 0.102 | 0.265 | 1.3 × 10^−15^ | 4/5 |
| **Control** | 0.199* | 0.224* | 0.283* | 0.189* | 0.071 | 0.136* | 0.235* | 0.283* | 0.210* | 0.066 | 0.190 | 2.6 × 10^−12^ | 4/5 |
| **Visual** | 0.183* | 0.187* | 0.349* | 0.230* | 0.061 | 0.115 | 0.138* | 0.320* | 0.182* | 0.039 | 0.180 | 7.7 × 10^−9^ | 3/5 |
| **Subcortical** | 0.155* | 0.153* | 0.239* | 0.229* | 0.107* | 0.142* | 0.147* | 0.224* | 0.254* | 0.129* | 0.178 | 1.3 × 10^−15^ | 5/5 |
| **Dorsal Attention** | 0.152* | 0.103 | 0.283* | 0.182* | 0.051 | 0.101 | 0.101 | 0.223 | 0.176* | 0.014 | 0.139 | 2.9 × 10^−6^ | 1/5 |
| **Limbic** | 0.128* | 0.134* | 0.053 | 0.119* | 0.009 | 0.036 | 0.091* | 0.052 | 0.103* | −0.014 | 0.071 | 6.5 × 10^−6^ | 2/5 |

Supplemental Table 2. Network permutation importance for the PCR and elastic-net models on the five held-out datasets. Values are the mean increase in mean absolute error (MAE, years) over 1,000 iterations in which 10 nodes of the network were permuted. * FDR-corrected q < 0.05 within that model and dataset (one-sided permutation test that the MAE increase exceeds 0, corrected across the nine networks). Cross-dataset columns: Mean ΔMAE is the mean MAE increase across both models and all five datasets; FDR q is the FDR-corrected value after Fisher-combining the permutation p values across the two models within each dataset and then across the five datasets; Both models is the number of datasets in which the network was significant in both models.
